# Genome-wide analysis of birth year reveals temporal shifts in genetic variation across birth cohorts in All of Us Research Program

**DOI:** 10.64898/2026.12.17.26370784

**Authors:** Geyu Zhou, Wesley J. Wang, Robbee Wedow, Evelina T. Akimova

## Abstract

Understanding changes in genetic variation across generations is important for studying evolutionary and demographic processes and population health. We conducted genome-wide association studies of birth year among approximately 325,000 All of Us participants from three genetically inferred ancestry groups, born between 1900 and 2005. We identified six loci among European-ancestry participants, one among European–African ancestry participants, and two among European–African–Amerindigenous ancestry participants. Among European-ancestry participants, *APOE* ε4 frequency was substantially lower in the earliest-born cohorts, consistent with selective survival or participation, whereas other loci exhibited frequency differences even among cohorts born after 1960. Birth-year-associated genetic variation was correlated with fertility, reproductive timing, ADHD, educational attainment, and other traits, but only fertility correlation persisted after 1960. Accounting for birth-year-associated variation attenuated the genetic correlation between educational attainment and number of children from −0.40 to −0.16, showing that temporal genetic variation can shape estimates of shared genetic architecture.

## Introduction

The human genome reflects the cumulative effects of evolutionary forces operating within changing environmental and demographic contexts. Natural selection can alter allele frequencies when genetic variants are associated with differences in survival or reproductive success, while genetic drift, migration, population structure, and demographic change can also reshape the genetic composition of populations over time. Detecting temporal changes in allele frequencies in contemporary populations therefore provides an opportunity to study how evolutionary and demographic processes continue to shape human genetic variation. Differences in the frequencies of disease-associated genetic variants across birth cohorts may also have implications for population health, potentially contributing to generational differences in disease burden and the predictive performance of genetic risk scores.

Studies of natural selection in humans have traditionally focused on comparisons of ancient and modern DNA to identify genetic variants exhibiting shifts in allele frequency driven by directional selection, including variants associated with lactase persistence, immunity, and skin pigmentation [1, 2]. Recent ancient-DNA studies further demonstrate that directional selection has produced measurable changes in trait-associated genetic variation across thousands of years [2]. Yet considerably less is known about genetic change occurring across the much shorter timescales represented by contemporary human generations.

Complementary to studies of ancient DNA, an increasing number of studies have investigated ongoing natural selection in contemporary human populations based on population genetic data [3, 4]. One approach to studying natural selection relies on proxy measures of fitness based on reproductive success. Using this framework, studies have reported significant genetic correlations between reproductive success and a wide range of complex traits such as body-mass index (BMI) and life span [5, 6], as well as associations between reproductive success with polygenic risk scores of other phenotypes such as educational attainment in the United States and Iceland [7, 8]. These studies provide evidence that genetic variation associated with contemporary reproductive behavior can contribute to differences in fitness, but approaches centered on reproductive outcomes do not capture genetic influences operating through viability and survival.

A complementary strategy examines changes in allele frequencies across individuals reaching different ages, thereby identifying genetic variants associated with viability. For example, Wu et al. performed a genome-wide association studies (GWAS) of birth-year-specific infant mortality rates in UK Biobank and identified two genome-wide significant loci at *LCT* and *TLR6-TLR1-TLR10*, which are known targets of positive selection in Europeans [9]. Mostafavi et al. detected age-dependent changes in allele frequencies of variants at *APOE* and *CHRNA3*, which are associated with Alzheimer’s disease and smoking behavior respectively, providing evidence of viability selection acting later in life [10]. In cross-sectional biobank studies, however, differences in allele frequencies across birth cohorts may reflect not only selection across generations but also genetic differences in survival to recruitment, cohort-specific participation, migration, and population structure. Because birth year determines age at recruitment, these processes may also introduce associations between age and genetic variation that cannot necessarily be accounted for by including age as a covariate.

Here we propose a complementary approach for detecting and characterizing temporal genetic change in modern human populations by performing genome-wide association studies (GWAS) of birth year in large population biobanks. Although birth year is not a biological trait, genetic variants associated with birth year reflect systematic differences in allele frequencies across successive birth cohorts. Rather than treating these associations as direct evidence of a single evolutionary mechanism, we combine locus-specific allele-frequency trajectories with genome-wide genetic correlation and longitudinal polygenic score analyses to characterize the traits associated with these temporal changes and evaluate patterns consistent with reproductive and viability and ascertainment processes. We first applied our approach to identify variants exhibiting allele-frequency differences across birth cohorts in the All of Us Research Program [11]. The extensive temporal span of the All of Us cohort provides an opportunity to examine genetic differences across generations exposed to markedly different social-economic and public health environments in the United States. We then performed genetic correlation and longitudinal polygenic score (PGS) analyses to characterize the complex traits associated with these allele frequency shifts. Finally, we examine the extent to which birth-year-associated variation is embedded in GWAS of fertility and educational attainment, and how accounting for this variation may alter our understanding of the shared genetic architecture of complex traits. Together, these analyses provide a genome-wide view of temporal genetic differences across contemporary human generations and a framework for investigating the demographic and evolutionary processes that may generate them.

## Results

### Demographic Profile of Participants in All of Us Research Program

The birth years of participants in All of Us covers a broad timespan ranging from early 1900s to 2000s in the United States (Figure 1). Most participants were born between the 1940s and the 1980s, consistent with the high birth rates observed during the post–World War II Baby Boom. Relatively fewer participants were born before the 1930s because individuals from these birth cohorts had reached advanced ages at the time of enrollment (2018-2023). Likewise, fewer participants were born in the most recent birth cohorts, since only adults are eligible to enroll in the All of Us Research Program.

**Figure 1.**
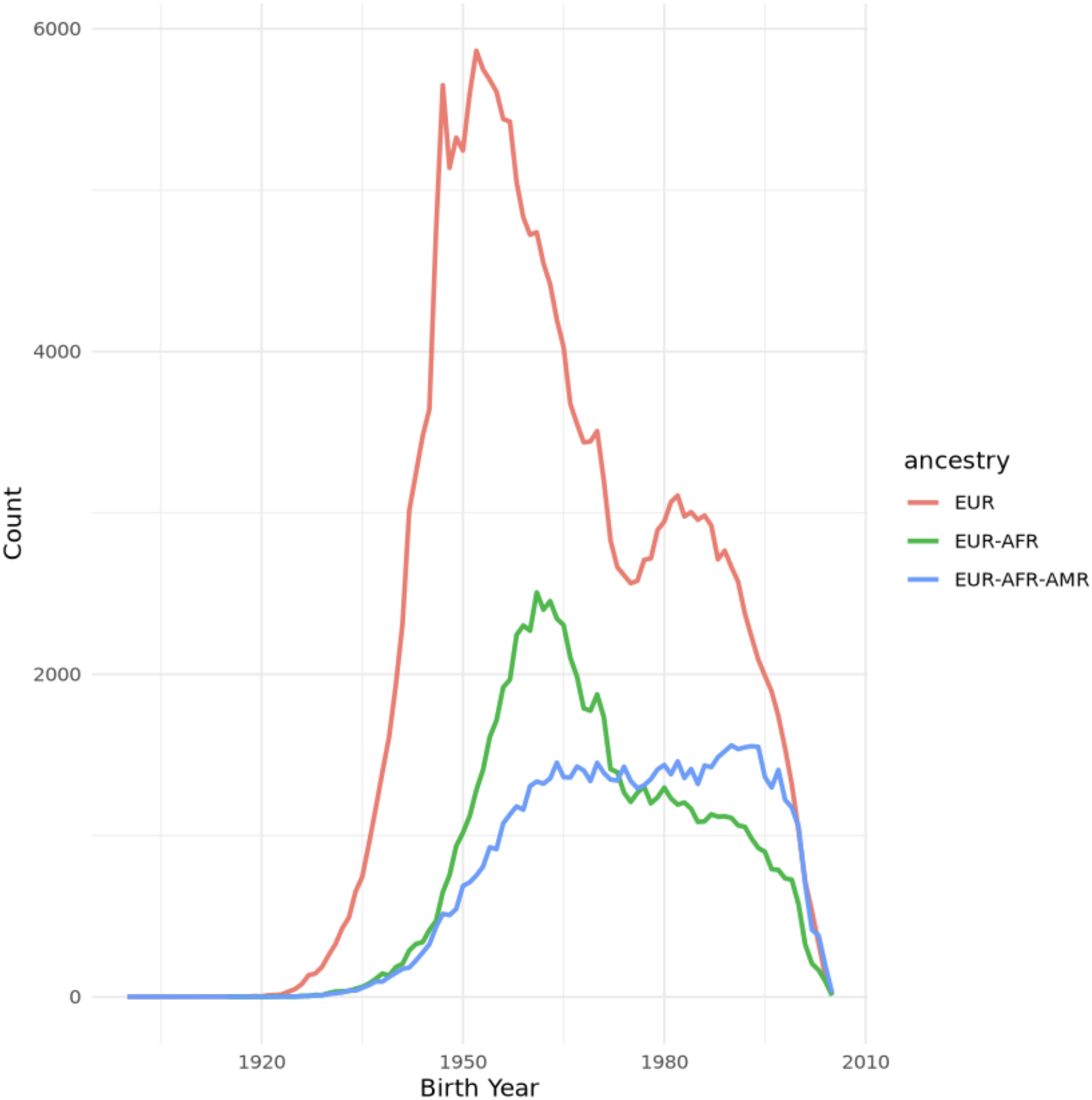
Plot of number of birth year of participants defined by genetic ancestry groups in All of Us. EUR-AFR denotes European-African admixed individuals, EUR-AFR-AMR denotes European–African–Amerindigenous admixed individuals, and EUR denotes individuals of European ancestry.

### GWAS Identifies Genetic Loci Associated with Birth Year

We performed a GWAS on continuous birth year among unrelated participants based on All of Us v8 data in each ancestry group. The analysis included 5,631,775 common single nucleotide polymorphisms (SNPs) from 190,809 individuals of European (EUR) ancestry, 9,990,545 common SNPs from 70,640 of European–African (EUR-AFR) ancestry, and 6,238,783 common SNPs from 63,994 of European–African–Amerindigenous (EUR-AFR-AMR) ancestry. We adjusted for covariates including intercept, top 10 principal components and sex at birth.

Following previous work [9, 12], for European GWAS summary statistics we additionally adjusted standard errors (SE) of effect sizes using the intercept from LD score regression (LDSC) as 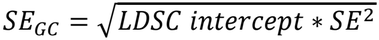 to conservatively control the type I error. This adjustment accounts for slight inflation in test statistics not due to polygenicity (LDSC intercept = 1.16), which may arise because individuals sharing the same birth year have identical phenotypic values.

In the European–African ancestry analysis, one locus (rs2168406 in *COL14A1*) reached genome-wide significance. In the European–African–Amerindigenous ancestry analysis, two loci achieved genome-wide significance: rs79063554 in *SRFBP1* and rs113277102 in *PTBP3*. In the European ancestry analysis, 6 loci reached genome-wide significance (Table 1). SNP heritability was significant for European ancestry analysis after adjusting SE using LDSC intercept (h^2^ = 0.050, SE = 0.0035). Because most signals were identified in European ancestry analyses, the following analyses focus primarily on individuals of European ancestry.

**Table 1.**
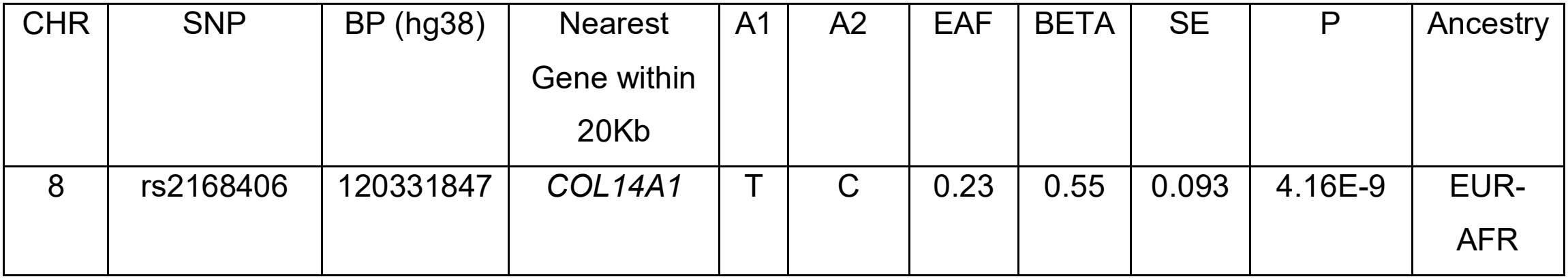
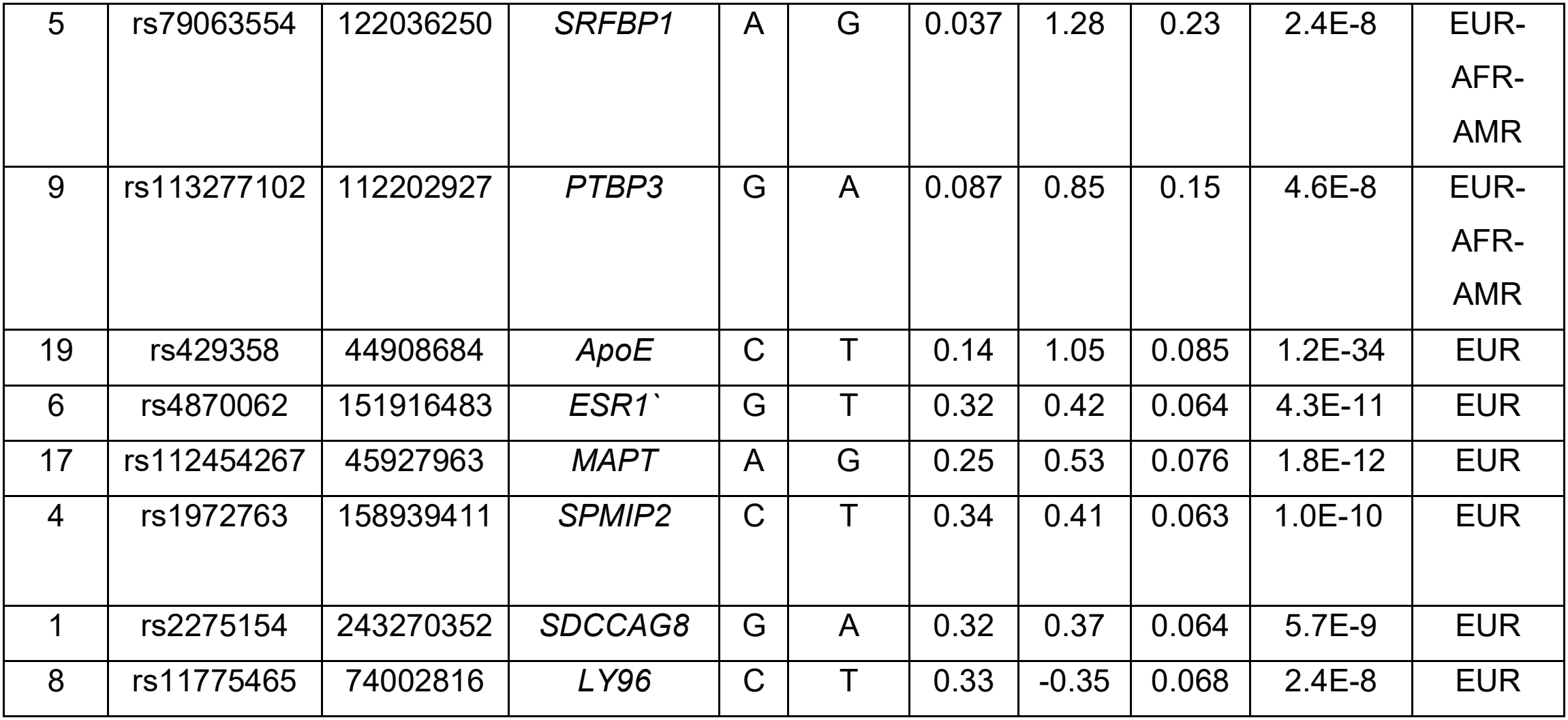
Leading variants of genome-wide significant loci associated with birth year in three ancestry groups.

| CHR | SNP | BP (hg38) | Nearest Gene within 20Kb | A1 | A2 | EAF | BETA | SE | P | Ancestry |
|---|---|---|---|---|---|---|---|---|---|---|
| 8 | rs2168406 | 120331847 | *COL14A1* | T | C | 0.23 | 0.55 | 0.093 | 4.16E-9 | EUR-AFR |
| 5 | rs79063554 | 122036250 | *SRFBP1* | A | G | 0.037 | 1.28 | 0.23 | 2.4E-8 | EUR-AFR-AMR |
| 9 | rs113277102 | 112202927 | *PTBP3* | G | A | 0.087 | 0.85 | 0.15 | 4.6E-8 | EUR-AFR-AMR |
| 19 | rs429358 | 44908684 | *ApoE* | C | T | 0.14 | 1.05 | 0.085 | 1.2E-34 | EUR |
| 6 | rs4870062 | 151916483 | *ESR1`* | G | T | 0.32 | 0.42 | 0.064 | 4.3E-11 | EUR |
| 17 | rs112454267 | 45927963 | *MAPT* | A | G | 0.25 | 0.53 | 0.076 | 1.8E-12 | EUR |
| 4 | rs1972763 | 158939411 | *SPMIP2* | C | T | 0.34 | 0.41 | 0.063 | 1.0E-10 | EUR |
| 1 | rs2275154 | 243270352 | *SDCCAG8* | G | A | 0.32 | 0.37 | 0.064 | 5.7E-9 | EUR |
| 8 | rs11775465 | 74002816 | *LY96* | C | T | 0.33 | -0.35 | 0.068 | 2.4E-8 | EUR |

### Variants with Change of Allele Frequencies Across European Birth Cohorts in All of Us

For birth year GWAS, a positive effect size indicates that the allele is more frequent among individuals born in more recent birth cohorts than in earlier cohorts, whereas a negative effect size indicates that the allele is more frequent among individuals born in earlier birth cohorts. Therefore, we next examined allele frequency shifts of the identified loci across birth cohorts. Allele frequencies of variants were reported in bins of 10-year intervals, except for 1900-1929 because of the relatively small number of participants from the early birth cohort.

The most significant variant is rs429358-C in the European ancestry, which contributes to the *APOE* ε4 allele and is one of the most well-known genetic risk factors for late-onset Alzheimer’s disease and coronary heart disease in Europeans [13]. The allele frequency of rs429358-C is relatively stable among individuals born after the 1950s but declines progressively in earlier birth cohorts (Figure 3A). This pattern is consistent with the elevated risk of developing late-onset Alzheimer’s disease after age 65, as individuals carrying the rs429358-C allele are less likely to survive to advanced ages or actively enroll in the All of Us Research Program due to cognitive decline. This finding replicates previous results from the Genetic Epidemiology Research on Adult Health and Aging (GERA) cohort [10]. Notably, among the 469 unrelated European individuals born between 1900 and 1929 (>89 years old at recruitment), almost none (N < 20) were homozygous for the rs429358-C allele, while 71 were heterozygous. The allele frequency of rs429358-C was 7.5% in 1900-1929 cohort, consistent with the reported frequency of *APOE* ε4 among individuals aged >90 years in other European cohorts (8.9% from 90+ study [14], 8.3% from another European study [15]). The near 50% reduction in allele frequency of rs429358-C in earlier-born cohorts suggests substantial age-related mortality selection of the *APOE* ε4 allele, and supports the potential value of incorporating *APOE* ε4 status into population-based, risk-stratified prevention strategies for older adults [16].

**Figure 2.**
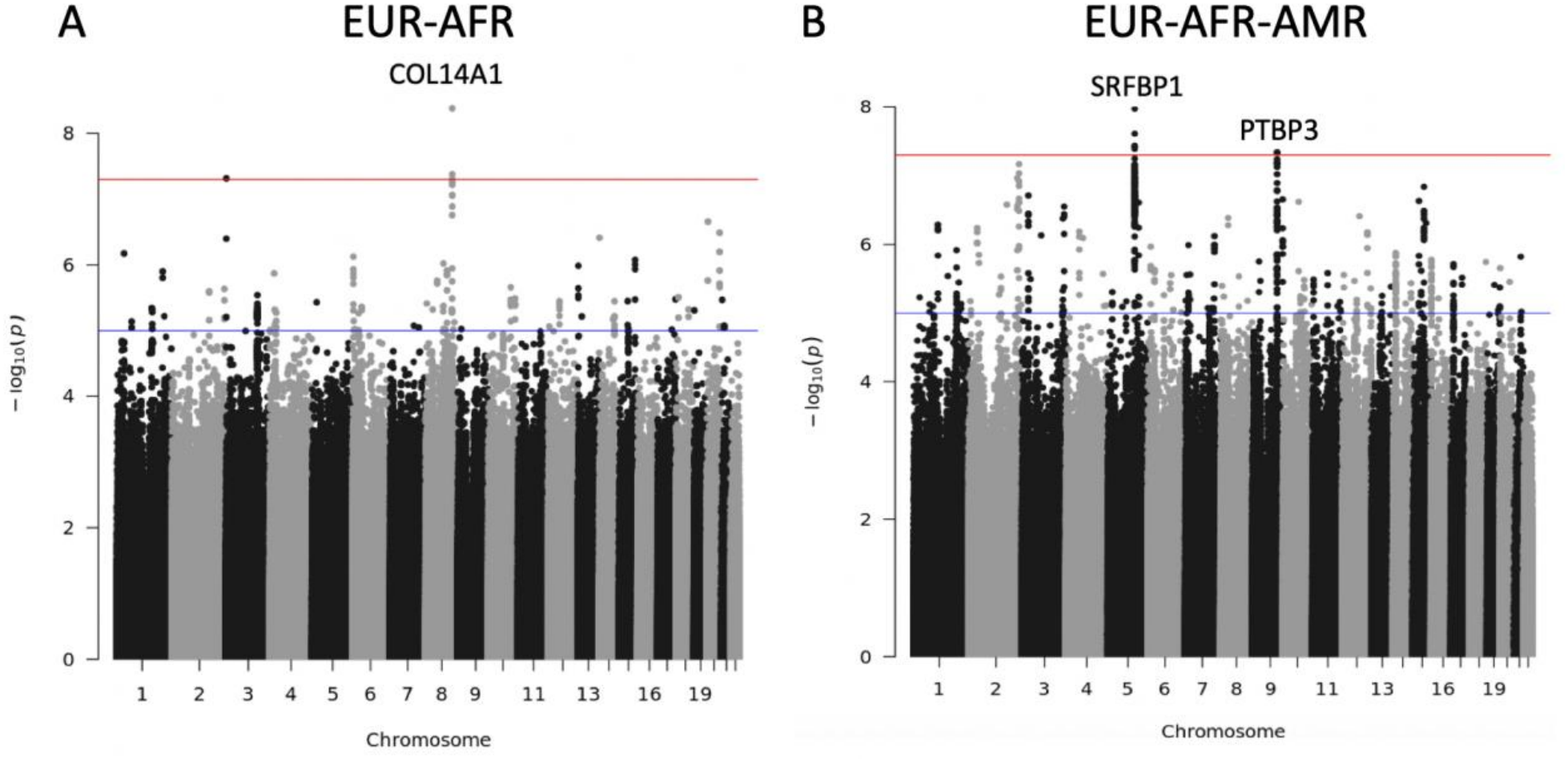
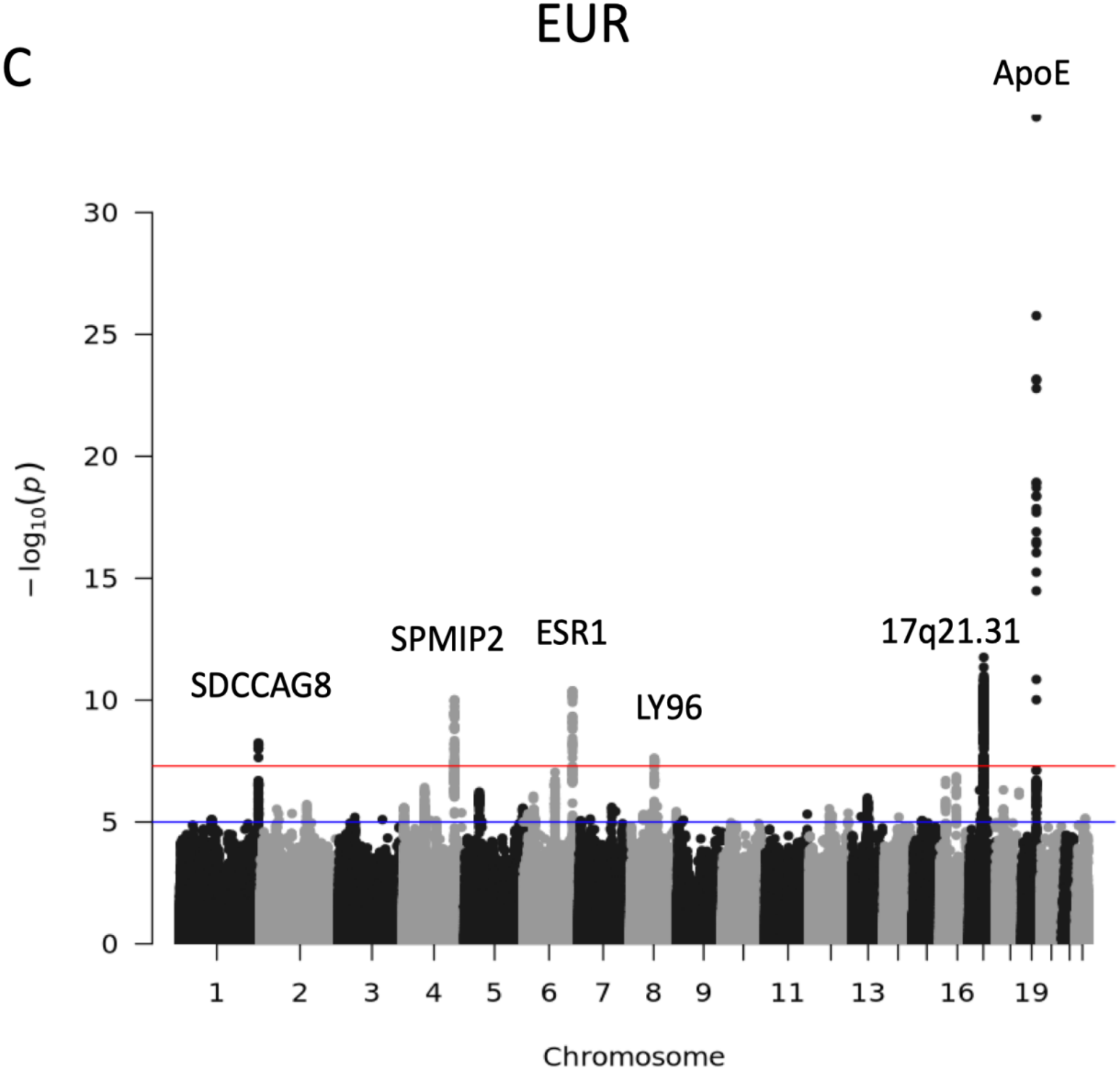
Manhattan plot showing the association of genetic variants with birth year in European-African ancestry (A), European–African–Amerindigenous ancestry (B), and European ancestry (C).

**Figure 3.**
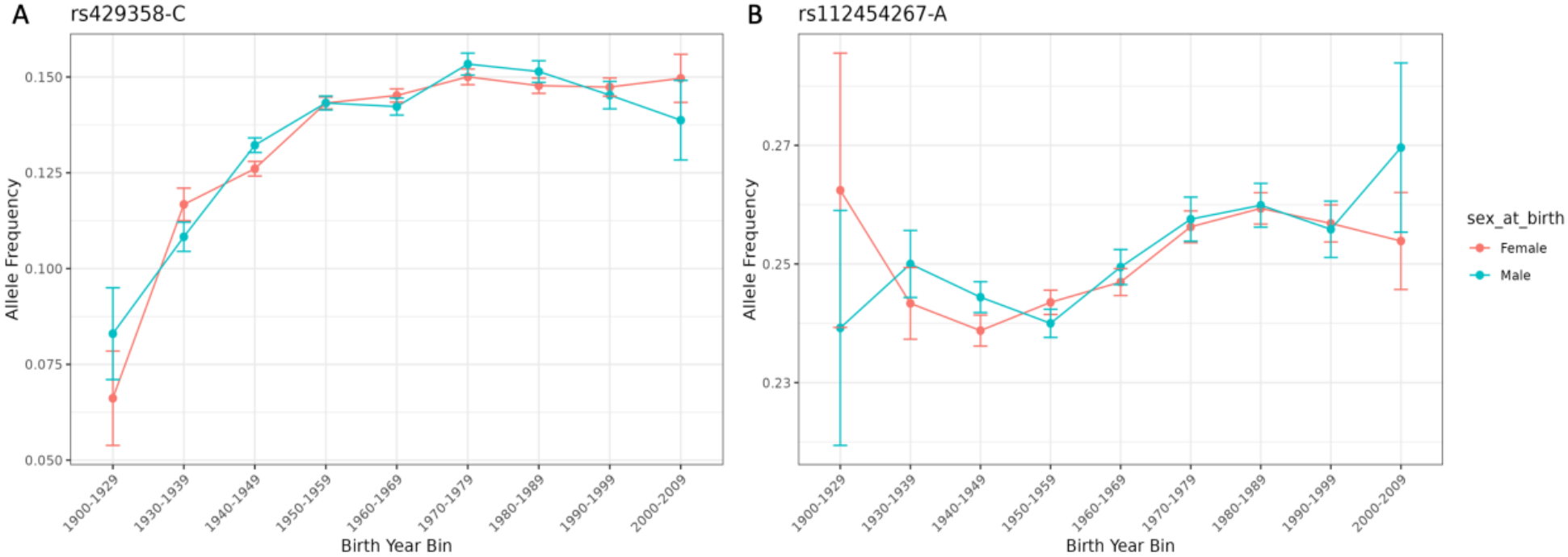
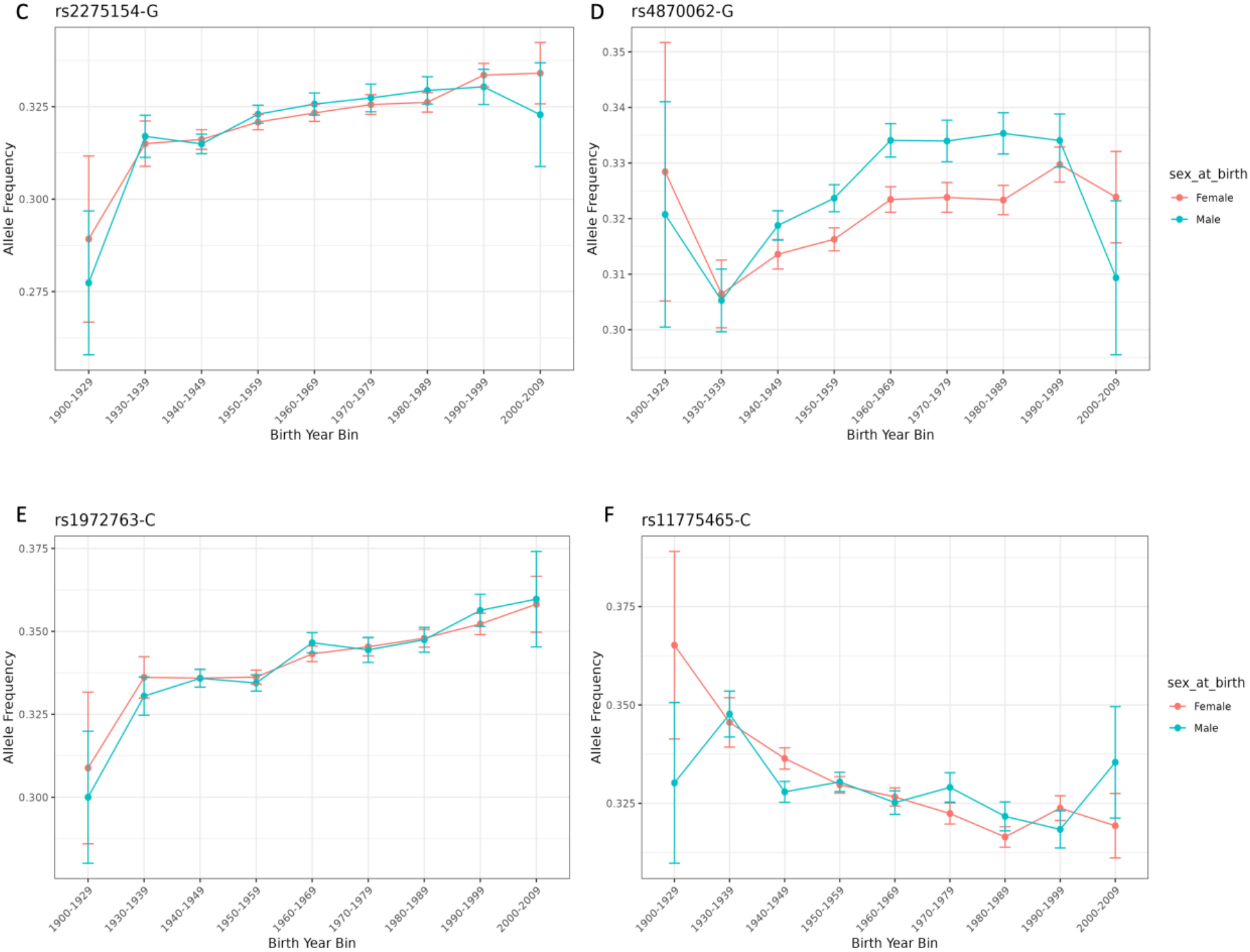
Allele frequencies of leading SNPs stratified by birth cohorts and sex in the All of Us participants of European ancestry. Dots represent the point estimates of allele frequency, and the intervals indicate the standard errors of the estimator.

Another well-known signal is the 17q21.31 region in the European ancestry, a ∼900kb inversion polymorphism with two major haplotypes H1 (non-inverted) and H2 (inverted) containing several genes, including *MAPT, CRHR1, KANSL1* and *NSF* [17]. The leading SNP rs112454267-A in *MAPT* is in strong linkage disequilibrium with the canonical H2-tagging SNPs rs1800547-G (r^2^ = 0.978) and rs9468-C (r^2^ = 0.973). Thus, the observed increase in the frequency of the rs112454267-A allele (Figure 3B) is consistent with previous evidence of positive selection acting on the H2 haplotype in Iceland, which is potentially driven by increased female fertility [17].

Other lead variants exhibiting increasing allele frequencies across birth cohorts in individuals of European ancestry are shown in Figure 3C–E, including SNPs in *ESR1, SPMIP2*, and *SDCCAG8. ESR1* encodes the estrogen receptor alpha that is activated by the sex hormone estrogen. rs4870062-G in *ESR1* showed a higher allele frequency in males than in females in the middle birth cohort, and is previously reported to be associated with increased number of children ever born (β = 0.02, P = 1.23E-18) [18]. *SPMIP2* encodes protein expressed predominantly in the testis. Although its precise molecular function remains incompletely characterized, studies have shown the association of *SPMIP2* with sex hormone-binding globulin measurement [19]. The leading SNP rs1972763-C is in linkage with rs11737459-T (r^2^ = 0.74), which is associated with educational attainment in previous study (β = -0.01, P = 4E-21) [20]. *SDCCAG8* is involved in ciliary and centrosome function, with mouse model demonstrating its essential role in spermatogenesis and neural development [21, 22]. The leading SNP rs2275154-G is also associated with educational attainment (β = -0.02, P = 2E-44) [20]. In contrast, the lead variant near *LY96* exhibited a decreasing allele frequency across birth cohorts (Figure 3F). *LY96* encodes *MD-2*, an essential co-receptor of *TLR4* and plays an important role in innate immunity to gram-negative bacteria [23]. Collectively, these loci are located in or near genes with established roles in reproduction, neuronal or immune function, and display distinct patterns of temporal allele frequency changes across birth cohorts.

The patterns observed in Figure 3 provide further insight into the potential mechanisms underlying differences in allele frequencies across birth cohorts. If these differences were primarily driven by late-life mortality or selective participation at older ages, we would expect them to be concentrated among the oldest birth cohorts, with little variation among individuals who were still in mid-life at recruitment. This pattern is consistent with what we observe at *APOE*. In contrast, the lead variants at 17q21.31, *SPMIP2*, and *SDCCAG8* exhibit differences in allele frequencies even among cohorts born after 1960, who were younger than 60 at recruitment and had experienced relatively little age-related mortality. These findings suggest that late-life viability alone is unlikely to explain the observed cohort differences and point to the potential role of other processes, including differential reproduction in parental generations, cohort-specific participation, and changes in ancestral composition across birth cohorts.

### Genetic Correlation of European Birth Year with Complex Traits

We next investigated the traits related to variants exhibiting temporal changes in allele frequencies across birth cohorts. We estimated genome-wide genetic correlation between the GWAS summary statistics of birth year and a broad range of complex traits using LDSC (Figure 4A; Table S1) [24]. Compared with the conventional genetic correlation between two traits, birth year genetic correlation asks whether the genetic variants contributing to variation in a trait also show systematic changes in frequency across birth cohorts. A positive genetic correlation indicates that alleles with increasing allele frequencies are correlated with increased value of the trait, whereas a negative genetic correlation indicates that alleles with increasing allele frequencies are correlated with decreased value of the trait. Due to the limited availability of GWAS summary statistics and methods to estimate genetic correlation for admixed populations, we focused on individuals of European ancestry here.

**Figure 4.**
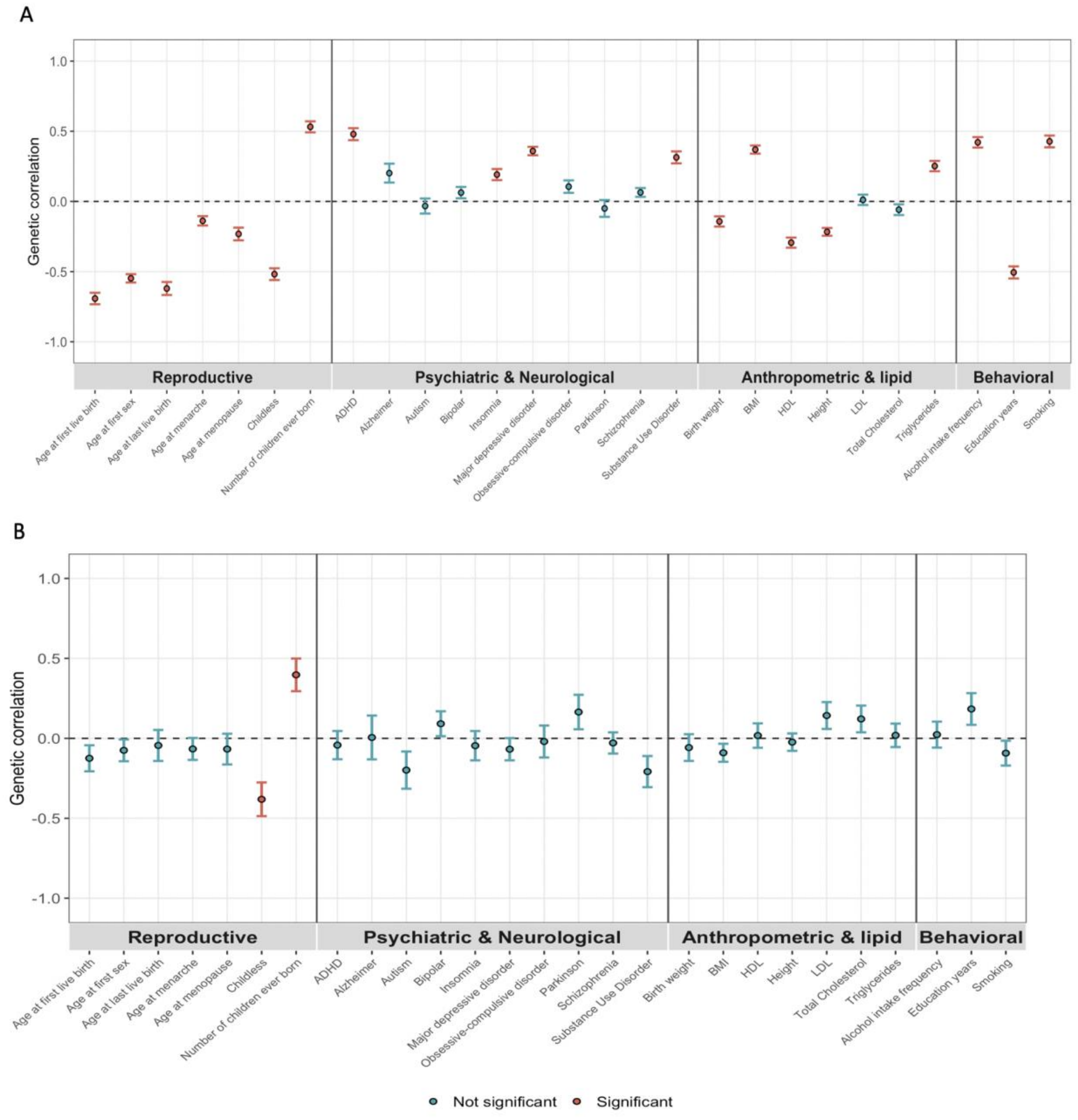
Genetic correlation between birth year and reproductive, psychiatric, anthropometric & lipid and behavioral traits estimated in European cohorts born (A) in1900-2005, and (B) after 1960. Dots represent the point estimates of genetic correlation, and the intervals indicate the standard errors. Significant correlations satisfying the Bonferroni correction threshold of P < 0.05/27 are marked in red.

We first examined genetic correlations with reproductive traits since several of the identified loci are located in genes involved in fertility and reproductive function [18]. We found significant negative genetic correlation of birth year with age at first birth, age at last live birth and childless, age at menarche, age at menopause, and significant positive genetic correlation with number of children ever born. These findings indicate that allele exhibiting increasing frequencies across birth cohorts are correlated with greater reproductive success and earlier reproductive timing. We next assessed genetic correlations using summary statistics of mental health and neurological disorders [25-34]. We found significant positive genetic correlation with ADHD, major depressive disorder, substance use disorder, and insomnia. Genetic correlation with Alzheimer is not significant after multiple test correction. The significant positive genetic correlation between birth year and ADHD is consistent with previous evidence that genetic liability for ADHD is associated with earlier reproductive timing and a greater number of children [35, 36].

We also evaluated genetic correlations using summary statistics from UK Biobank [37]. The genetic correlation between birth year in All of Us and participant age in UK Biobank (we will update with UKB birth year once access is restored) is -0.58 ± 0.10 (P = 1 × 10^−8^), suggesting that temporal patterns of allele frequency changes across birth cohorts are largely concordant between the two independent cohorts. Based on previous studies, we selected several anthropometric, lipid, and behavioral traits for further investigation [5, 9, 10]. We observed significant positive correlation with body mass index (BMI) and triglyceride, and significant negative correlation with height, birth weight, and high-density lipoprotein (HDL). Results for LDL and total cholesterol are not significant. For behavioral traits, we observed significant positive genetic correlation of birth year with smoking and alcohol intake frequency, whereas educational attainment showed a significant negative genetic correlation. The directions of the correlation for smoking, BMI, height, and educational attainment are consistent with previous findings based on birth-year mortality or relative lifetime reproductive success [5, 9].

Because changes in allele frequencies across birth cohorts may reflect both late-life survival and fertility-related selection, we repeated the birth year GWAS restricting the analysis to individuals born after 1960 (N = 98,790), who were generally younger than 60 years at recruitment. All previously significant GWAS loci became non-significant, which is not unexpected given the reduced statistical power resulting from the smaller sample size and narrower birth-year range (Supplementary Note). For genetic correlation analysis, only number of children ever born and childless remained significant (Figure 4B). Although reduced statistical power may partly account for these differences, the attenuation of genetic correlations with reproductive timing, psychiatric disorders, anthropometric and behavioral traits suggests that their associations with birth year may be particularly sensitive to the age and demographic composition of the sample. In contrast, the persistence of genetic correlations with fertility-related traits among more recent birth cohorts provides further support for the potential contribution of reproductive processes to temporal genetic variation, although other demographic and ascertainment processes cannot be ruled out.

### Temporal Variation in Polygenic Scores across Birth Cohorts

Complimentary to genetic correlation analysis, we also investigated whether the genetic components of complex traits have changed systematically across birth cohorts. To quantify temporal changes in genetic components, we calculated PGS for various complex traits and examined their mean values across birth cohorts in individuals of European ancestry in All of Us (Methods). We focused on European ancestry here due to the limited availability of GWAS summary statistics of relevant traits for other ancestry groups.

The mean PGS for Alzheimer’s disease decreases among individuals born before 1950 (Figure 5A), consistent with the decline in *APOE* ε4 allele frequency observed in Figure 3A. This decline is largely driven by *APOE ε4*, as the reduction in mean PGS is substantially attenuated when the analysis is restricted to individuals who do not carry *APOE ε4* (Supplementary Figure 1A). Polygenic score for NEB increases steadily from -0.2 standard unit (SU) to 0.2 SU over the past century (Figure 5B). The trajectory of genetic predisposition of ADHD, NEB, age at first live birth (AFB), and years of education is closely related, suggesting possible pleiotropic genetic effects on these traits (Figure 5C-5E). In contrast, the genetic predisposition to autism spectrum disorder (ASD) shows little evidence of temporal variation across birth cohorts (Figure 5F). This difference suggests that although ADHD and ASD share common genetic architecture, they also have distinct genetic components that can be separated out by examining the distribution of their PGS in specific social or demographic contexts [38]. In our case, the longitudinal shift in ADHD PGS, but not ASD PGS, suggests that the distinct ADHD-associated genetic component linked to reproductive traits may be captured by its temporal trajectory across birth cohorts. Because age-related mortality may be a confounding factor, we repeated the analysis among *APOE* ε4 non-carriers, given the substantially lower frequency of *APOE* ε4 and the lower genetic risk of Alzheimer’s disease among earlier birth cohorts. After excluding *APOE* ε4 carriers, the overall patterns remained largely unchanged except for Alzheimer’s disease, suggesting that the observed birth-cohort trajectories for ADHD, NEB and AFB are not primarily driven by *APOE* ε4 related viability selection (Supplementary Figure 1).

**Figure 5.**
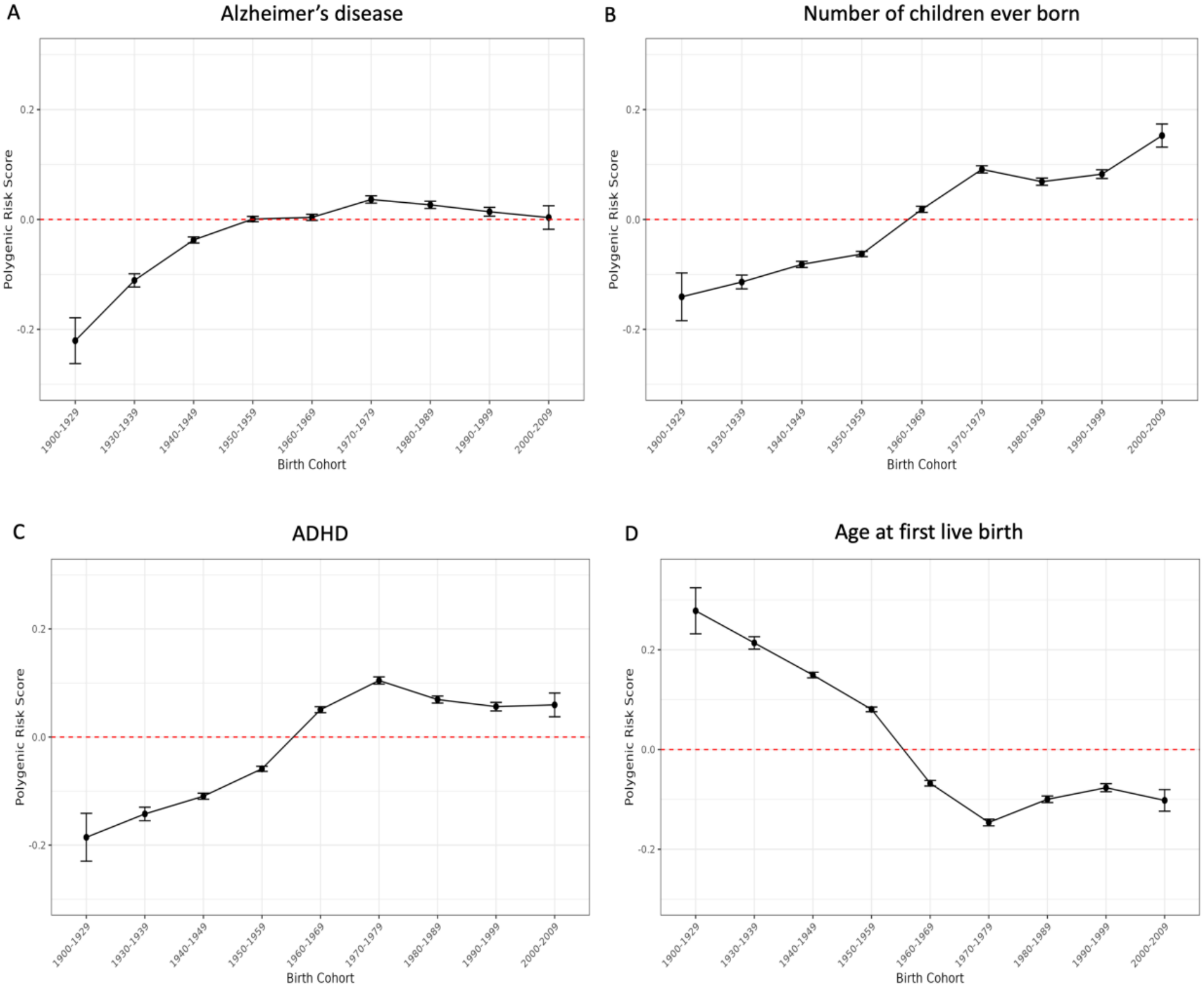
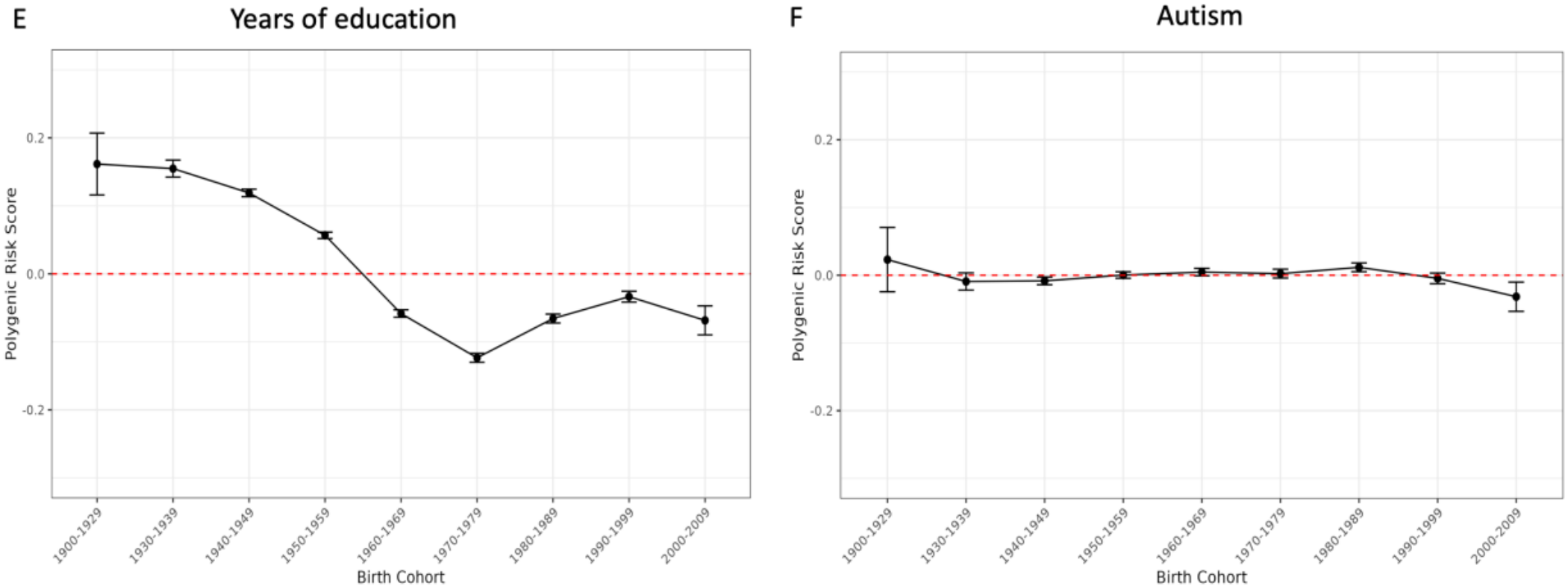
Trajectories of polygenic scores across birth cohorts. Polygenic scores were standardized to mean as 0 and standard deviation as 1. Points represent the mean polygenic score for each birth cohort, and error bars indicate ±1 standard error of the mean.

The genetic component of years of education shows an overall decreasing trajectory across the birth cohort from 1900 to 1979. This pattern contrasts with findings from ancient European genomes, in which EA polygenic scores (PGS) have been reported to increase over the past 10,000 years [2]. A similar decline in EA PGS across birth cohorts has been documented in Iceland [8], the United States [39] and the United Kingdom [40]. Notably, we observe a reversal in this trend around 1970, after which both EA and age-at-first-birth (AFB) PGS begin to increase rather than decrease. A more detailed analysis identifies the inflection points at approximately 1973 for EA PGS and 1971 for AFB PGS (Supplementary Figure 2). Because participants were recruited between 2018 and 2023, individuals born between 1900 and 1973 were approximately over 45 years of age or older at the time of recruitment. Thus, the observed decline in EA PRS across these birth cohorts may partly reflect differential survival to recruitment. Specifically, individuals with higher educational attainment and the associated genetic predisposition may have been more likely to survive to recruitment in earlier birth cohorts, potentially owing to their socioeconomic advantages and healthier lifestyles. Thus, we do not consider the decline of EA PGS as evidence of negative selection on educational attainment in contemporary European populations.

### Characterizing Birth-Year-Associated Variation in the Genetic Architecture of Complex Traits

Given the observed temporal changes in genetic components across birth cohorts, we applied GWAS by subtraction to partition genetic associations of traits into components associated with birth year and those independent of birth year [41]. We focused on number of children ever born (NEB), years of education (EA), and age of first birth (AFB), as these traits are known to exhibit temporal variation across birth cohorts. We note that these traits are primarily derived from the UK Biobank adjusting for age, and thus are unlikely to be substantially influenced by social and environmental factors specifically related to the birth year GWAS derived in US, unless such factors are shared between the US and UK European populations.

For NEB, most genetic association signals are attenuated or eliminated after GWAS by subtraction (Figure 6A), suggesting that a substantial proportion of the genetic associations identified in the NEB GWAS are attributable to genetic effects associated with birth year. These include variants potentially subject to temporal changes in allele frequency driven by natural selection, such as those in the *FADS1/2* locus. Similarly, most genetic associations of EA and AFB are attenuated after subtracting by birth year GWAS (Supplementary Figure 3). The genetic correlation between EA and NEB was −0.40 (SE = 0.04, P = 7.7E-29), but attenuated to −0.16 (SE = 0.05, P = 7E-4) when considering the birth year independent component of NEB (NEB subtracted by birth year) (Figure 6B). Following the previous literature, we also fitted a series of multivariate genetic regression model using GenomicSEM where trait Y was regressed on birth year and trait X to estimate the genetic association between Y and X conditional on birth year [42, 43]. Consistent with the genetic correlation results, the effect of EA on NEB was attenuated from -0.18 (SE = 0.02, P = 6.7E-24) to -0.08 (SE = 0.02, P = 1.4E-3) after conditioning on birth year (Figure 6C). Conditioning on birth year result in slight attenuation of the genetic associations of EA on age at first birth (AFB) but not age started smoking (Supplementary Figure 4). Together, these findings demonstrate that the extent to which genetic associations between complex traits are shared with birth-year-associated genetic variation differs across traits, highlighting the potential utility of birth-year GWAS for characterizing the temporal and demographic components of their shared genetic architecture.

**Figure 6.**
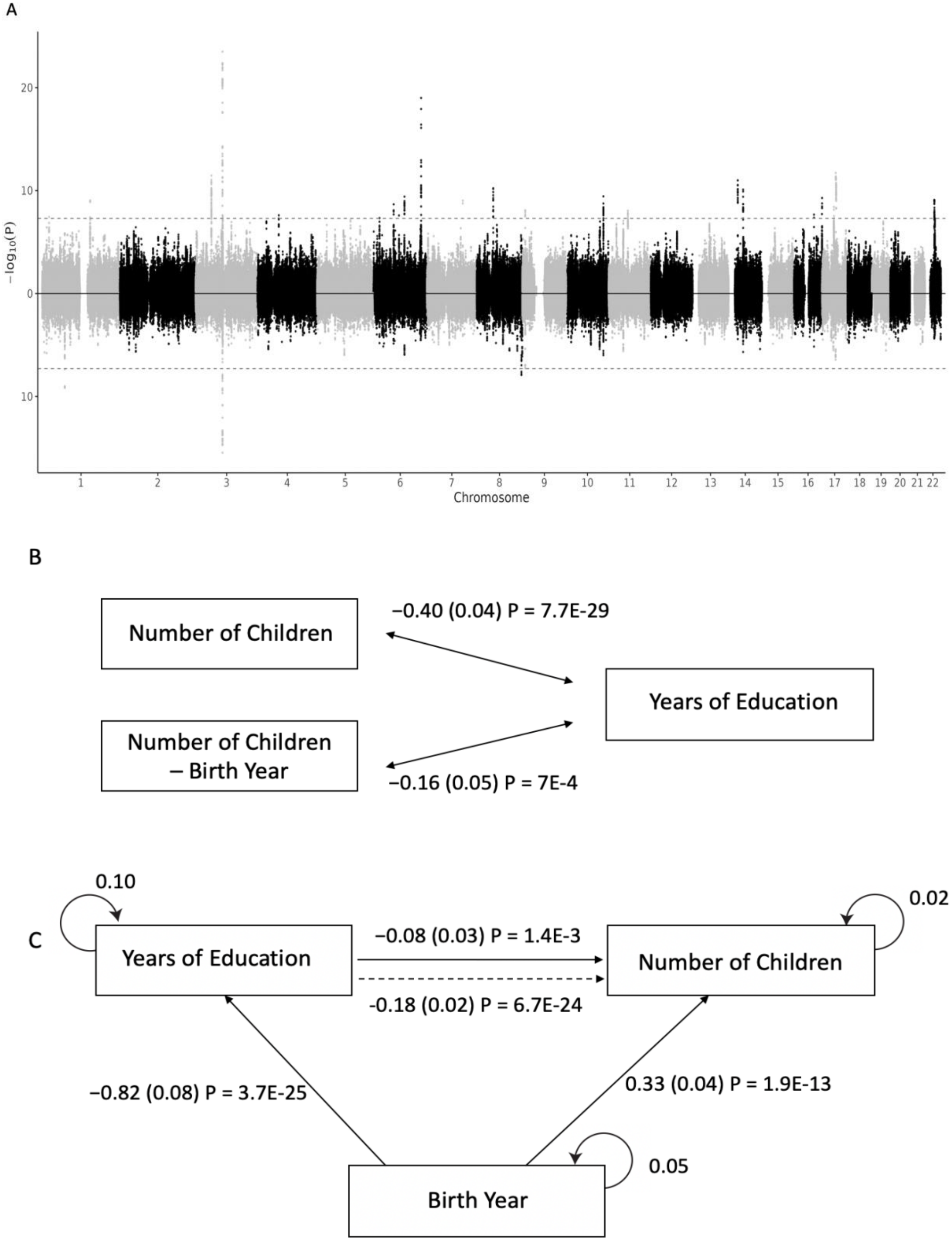
Genomic structural equation modeling (Genomic SEM) analysis of the genetic relationships between number of children, birth year, and educational attainment. (A) Miami plot comparing GWAS results for number of children (top) and number of children independent of birth year (bottom). (B) Genetic correlations (standard errors in parentheses) of birth year and number of children with the birth year independent component of number of children. (C) Path diagram illustrating the genetic multiple regression of number of children on years of education, conditional on birth year. The dashed path represents the regressing of number of children on years of education without adjustment for birth year.

## Discussion

In 1968, Richard Lewontin proposed that understanding natural selection in humans requires quantifying genotype-dependent differences age specific mortality and fertility schedules, an endeavor that was largely impractical at the time because the necessary large-scale longitudinal datasets were unavailable [44]. The emergence of large-scale biobanks now provides an unprecedented opportunity to revisit this question [10, 45].

Genetic variants can influence fitness through differences in reproductive success and survival. Selection acting on fitness-associated variants may contribute to shifts in allele frequencies across birth cohorts. In this work, we therefore sought to address a related but broader question: whether genetic variation differs systematically across contemporary human birth cohorts and which demographic and evolutionary processes may contribute to these temporal patterns. Identifying temporal genetic change in contemporary populations presents an important inferential challenge. Individuals from different birth cohorts are observed at different ages and may differ systematically in survival to recruitment, probability of study participation, migration history, and population composition. Therefore, an allele that differs in frequency between earlier- and later-born participants need not reflect an equivalent change in allele frequency across the underlying population, nor can such a difference be attributed solely to reproductive selection across generations. The observed pattern may also reflect genotype-dependent survival, cohort-specific participation, migration or gene flow, or residual population structure. Birth-cohort differences in genetic variation should therefore be interpreted as signatures of temporal genomic change whose underlying mechanisms require further characterization. Therefore, we proposed a framework of performing GWAS on birth year, followed by genetic correlation and longitudinal polygenic score analysis to investigate traits associated with allele frequencies shifts. Applying our framework to All of Us v8 revealed variants in several loci exhibiting allele frequency shifts across European birth cohort. The directions of these shifts are consistent with potential differences in reproductive success and survival. Variants associated with greater reproductive success exhibit increase in frequency, whereas variants associated with increased risk of late onset Alzheimer’s disease exhibit reduced frequencies among individuals from earlier birth cohorts. Notably, genetic correlations with number of children ever born and childlessness persisted even when restricting the analysis to individuals born after 1960, suggesting that the relationship between fertility-associated genetic variation and birth year cannot be readily explained by antagonistic pleiotropy mediated late-life mortality alone. From an evolutionary perspective, allele frequency change can be detected within few generations [46] and genetic variation affecting human reproductive fitness may continue to evolve under changing environmental conditions.

We investigated several potential sources of bias that could contribute to the observed pattern. First, because the United States is a country with substantial immigration and population movement, changes in the composition of the population across birth cohorts could alter allele frequencies over time. Restricting the analysis to individuals born in the United States did not substantially alter the association pattern observed in the European-ancestry population, suggesting that the findings are unlikely to be driven solely by differences between US-born and foreign-born participants (Supplementary Figure 5). Second, socioeconomic status (SES) may confound the observed association. SES is related to both demographic and environmental factors that vary across birth cohorts and may also be associated with changes in allele frequencies. We observed that birth year is negatively correlated with median house income of neighborhood (Supplementary Figure 6A). However, when we performed GWAS adjusting for median household income in the participant’s residential area, the results were highly consistent with those from the primary analysis (Supplementary Figure 6B). Adjusting for median household income attenuates the association between birth year and the genetic component of NEB by 8%. These results suggest that differences in neighborhood-level socioeconomic status, as captured by median household income, are unlikely to fully account for the observed associations. Third, residual population structure is an important consideration: restricting the proportion of Middle Eastern ancestry to less than 10% reduced the LDSC intercept from 1.43 to 1.16, highlighting the sensitivity of birth-year GWAS to the ancestral composition of the sample. Although we adjusted for genetic principal components and restricted our analyses to individuals born in the United States in a sensitivity analyses, these approaches cannot fully account for finer-scale population structure or intergenerational changes in ancestral composition. Further work is needed to distinguish the contribution of these processes from other sources of temporal genetic variation.

The closely aligned reversals in EA and AFB PGS trajectories in the early 1970s are particularly informative from a demographic perspective. Rather than exhibiting a continuous decline across successive birth cohorts, the genetic components of both traits follow non-linear trajectories, suggesting that the processes generating temporal genetic variation may themselves change over time. The expansion of educational opportunities, increased access to contraception, and changing patterns of educational assortative mating may have altered the relationship between educational attainment and reproductive behavior in parental generations, with potential consequences for the transmission of trait-associated genetic variation. Although we cannot distinguish these mechanisms from changes in selective survival and study participation, our findings illustrate how a single genome-wide estimate of genetic correlation with birth year may obscure substantial heterogeneity in the direction and magnitude of temporal genetic variation across birth cohorts.

Our findings also have important methodological implications for genetic studies that account for age in their analyses. If genetic variation is associated with the probability of surviving or participating in a study at a given age, adjusting for age as a covariate does not necessarily eliminate biases arising from selective survival and participation. Our GWAS-by-subtraction results further suggest that birth-year-associated genetic variation may contribute to associations observed in GWAS of other traits. For example, after accounting for genetic variation associated with birth year, the genetic correlation between educational attainment and number of children decreased in magnitude from −0.40 to −0.16. The magnitude of this attenuation raises a broader question about the extent to which what we interpret as shared genetic architecture between complex traits reflects the demographic and ascertainment processes through which genetic samples are generated. Importantly, birth-year-associated genetic variation may capture both genuine shared genetic influences on traits and variation arising from demographic processes, population structure, survival and participation. Its removal should therefore not be interpreted as eliminating bias or recovering the underlying genetic correlation between traits. Rather, the comparison of genetic associations before and after accounting for birth-year-associated variation provides an opportunity to assess their sensitivity to the temporal genetic structure of the sample. These findings highlight the potential utility of birth-year GWAS as a diagnostic tool for identifying temporal genetic structure in biobank samples.

These considerations are particularly relevant for genetic studies of human health, as large-scale biobanks typically combine individuals from birth cohorts that differ substantially in their historical exposures, disease burden, survival, and probability of study participation. If the genetic composition of these samples varies systematically across birth cohorts, the magnitude and interpretation of genetic associations with health outcomes, as well as estimates of shared genetic architecture between diseases and their risk factors, may depend partly on the birth-cohort composition of the discovery sample. This may also have implications for the performance and calibration of polygenic scores when applied to individuals from different generations, particularly when the relationship between genetic variation and health outcomes changes across historical and environmental contexts. Indeed, recent evidence demonstrates that polygenic associations with depressive symptoms vary not only across birth cohorts but also in response to economic recessions, highlighting the socio-historical specificity of polygenic prediction [47]. Our findings therefore highlight the importance of considering not only the ancestral but also the temporal and demographic composition of genetic discovery and target samples when interpreting genetic associations and evaluating their generalizability.

Our study has a few limitations. First, All of Us is not a representative sample of the general US population. Future replication in independent cohorts spanning a similarly broad range of birth years would help establish the robustness and generalizability of our findings. Second, we focused on European ancestry for genetic correlation and polygenic score analysis, largely because fertility-related GWAS summary statistics and genetic correlation methods specifically designed for admixed populations remain limited. Nevertheless, our findings demonstrate that the genetic composition of contemporary biobank samples varies across birth cohorts, highlighting the dynamic nature of human genetic variation. Understanding the evolutionary, demographic, and ascertainment processes that generate this variation is important not only for studying contemporary human populations but also for interpreting the genetic architecture of complex traits and evaluating the generalizability of genetic findings across generations.

## Methods

### Genotype Data Processing and GWAS

For All of Us, individuals of European, European-African, European–African–Amerindigenous ancestry were selected based on the genetically predicted ancestry in the auxiliary file provided by All of Us. For Europeans, we additionally restricted the proportion of middle eastern ancestry to be less than 10% to reduce potential confounding due to population structure. The additional restriction reduced the LDSC intercept from 1.43 to 1.16. We removed related individuals based on the maximal set of unrelated samples provided by All of Us. We used PLINK2 to extract bi-allelic common variants with minor allele frequency greater than 0.01 (--max-alleles 2 --maf 0.01) from the All of Us ACAF v8 whole genome sequencing PGEN file for each ancestry group [48]. For European ancestry, we additionally applied Hardy-Weinberg equilibrium filter using --hwe 1e-5 0.001. For admixed populations, we did not apply Hardy-Weinberg equilibrium filter. GWAS of birth year was performed by PLINK2 adjusting for covariates including intercept, top 10 principal components and sex at birth. In the Supplementary Note, we show that, under certain conditions, birth year GWAS is asymptotically equivalent to logistic regression of allele frequencies across birth-year bins. The statistical power of birthyear GWAS is determined by allele frequency, sample size, variance in birth year, and the magnitude of change.

### Genetic Correlation and Multivariate GWAS

We used LDSC [49] to estimate the SNP heritability, intercept, and genetic correlation of birth year with 27 complex traits using public GWAS summary statistics independent of All of Us (Supplementary Table 1). UKB GWAS summary statistics were obtained from Neale lab (https://www.nealelab.is/uk-biobank/) and have been adjusted for age and age squared. GWAS summary statistics were munged to overlap with HapMap3, while removing SNPs that are strand-ambiguous or have low effective sample sizes. We performed GWAS by subtraction and multivariate genetic association using the R package GenomicSEM [42].

### Construction of Polygenic Score

Genetic effects of SNPs on selected traits were estimated using SDPR [50], with the corresponding munged GWAS summary statistics and 1000 genome European reference panel as input [51]. For each participant, polygenic scores were constructed using PLINK2 as the weighted sum of genotype dosages with SDPR derived genetic effects.

### Contributions

G.Z. and E.T.A. conceived and designed the study. G.Z. curated the data. G.Z., R.W., and E.T.A. performed the analyses. W.J.W. contributed to the literature review and interpretation of the results under the supervision of E.T.A. G.Z. and E.T.A. drafted the manuscript. G.Z., R.W., and E.T.A. reviewed the manuscript. All authors approved the final manuscript.

## Data Availability

Data and code are available at available at https://github.com/eldronzhou/AoU-birth-paper.

## Acknowledgements

This work was supported by the AnalytiXIN fellowship from the Central Indiana Corporate Partnership to G.Z. and R.W. We thank the participants of the UK Biobank and conducted the research under the approved data request (ref: 837784). We gratefully acknowledge All of Us participants for their contributions, without whom this research would not have been possible. We also thank the National Institutes of Health’s All of Us Research Program for making available the participant data examined in this study.

## Data availability

All of Us data are available to authorized researchers through the All of Us Researcher Workbench (https://www.researchallofus.org); individual-level genomic data are in the Controlled Tier. Full birth-year GWAS summary statistics will be deposited to GWAS Catalog upon acceptance of the manuscript. The Hapmap3 subset of birth-year GWAS summary statistics is publicly available at https://github.com/eldronzhou/AoU-birth-paper. Sources of the public GWAS summary statistics used are listed in Supplementary Table 1.

## Code availability

Analysis code is available at https://github.com/eldronzhou/AoU-birth-paper. Analyses used PLINK2 (v2.0), LDSC (v1.0.1), GenomicSEM (v0.0.3d) and SDPR (latest version).

## Ethics

The All of Us Research Program protocol was approved by the All of Us Institutional Review Board, and all participants provided informed consent. This study analyzed de-identified data through the Researcher Workbench under the All of Us Data Use and Registration Agreement, which has been approved by Purdue Human Research Protection Program under IRB-2025-1268. UK Biobank has approval from the North West Multi-centre Research Ethics Committee; this research was conducted under application 837784.

## Supplementary Materials

**Supplementary Figure 1.**
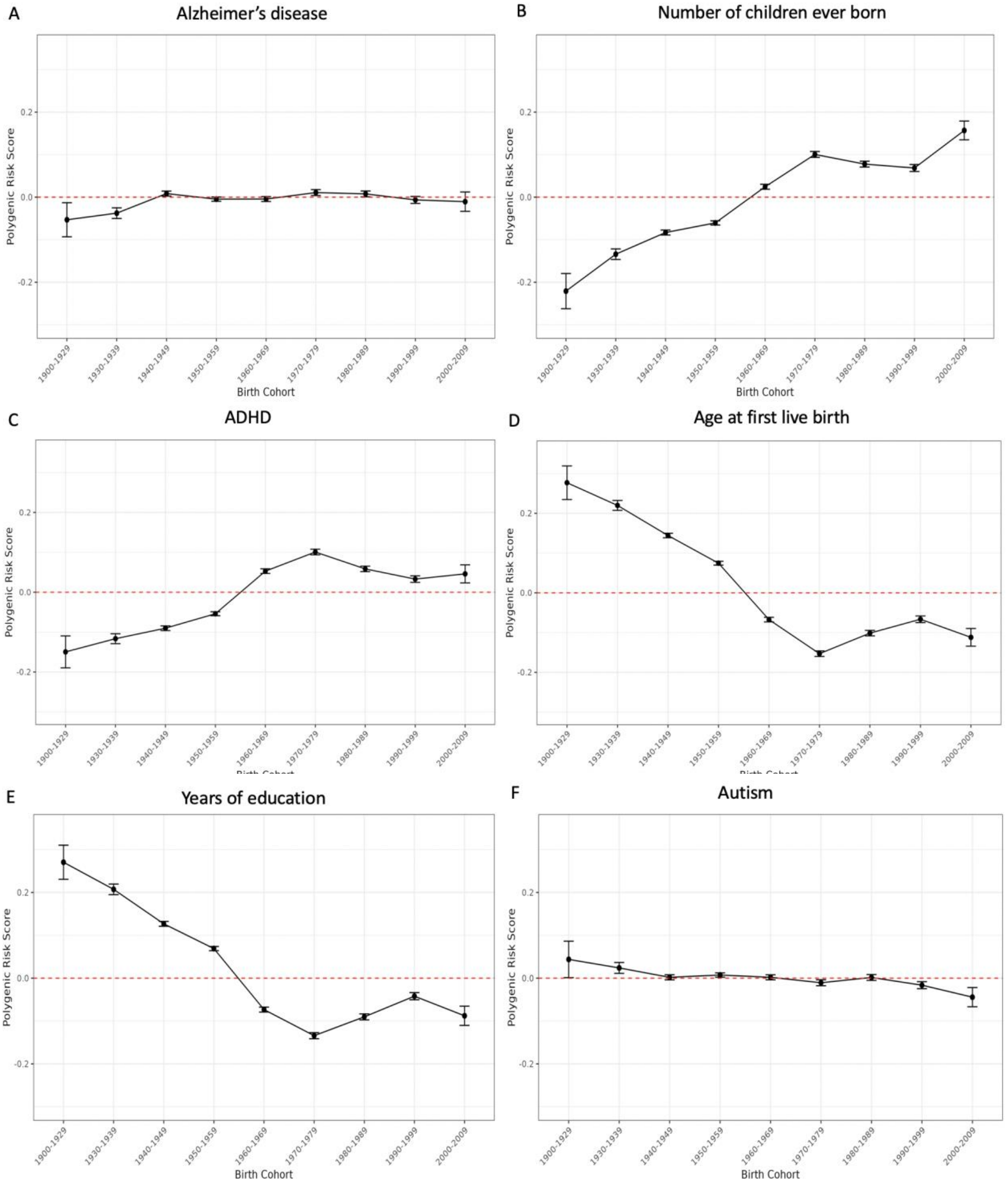
Trajectories of polygenic scores across birth cohorts in *APOE* ε4 non-carriers. Polygenic scores were standardized to mean as 0 and standard deviation as 1. Points represent the mean polygenic score for each birth cohort, and error bars indicate ±1 standard deviation of polygenic score for each birth cohort.

**Supplementary Figure 2.**
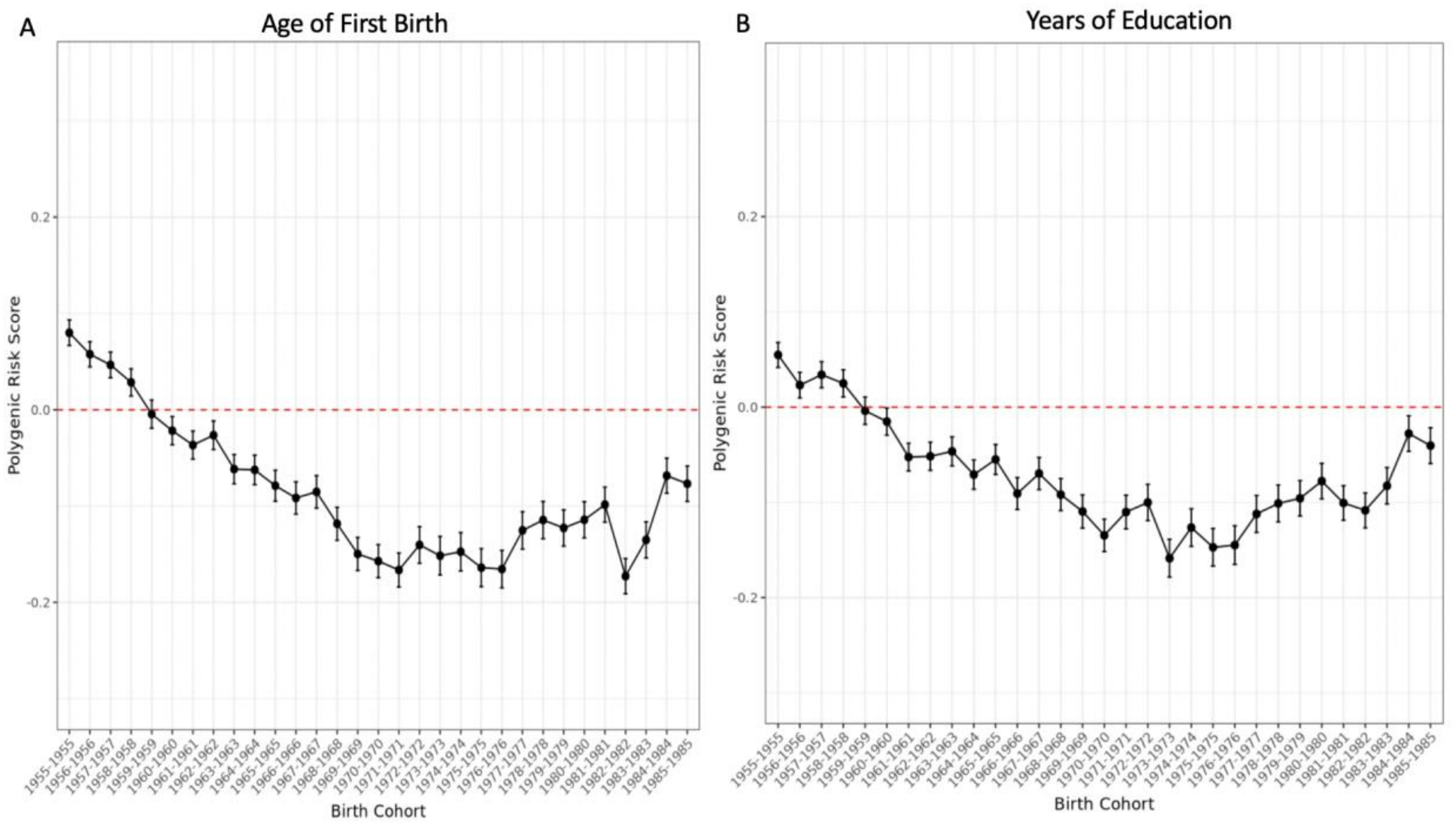
Trajectory of polygenic scores across birth cohorts for (A) age of first birth and (B) years of education from 1955 to 1985. Polygenic scores were standardized to mean as 0 and standard deviation as 1. Points represent the mean polygenic score for each birth cohort, and error bars indicate ±1 standard error of the mean.

**Supplementary Figure 3.**
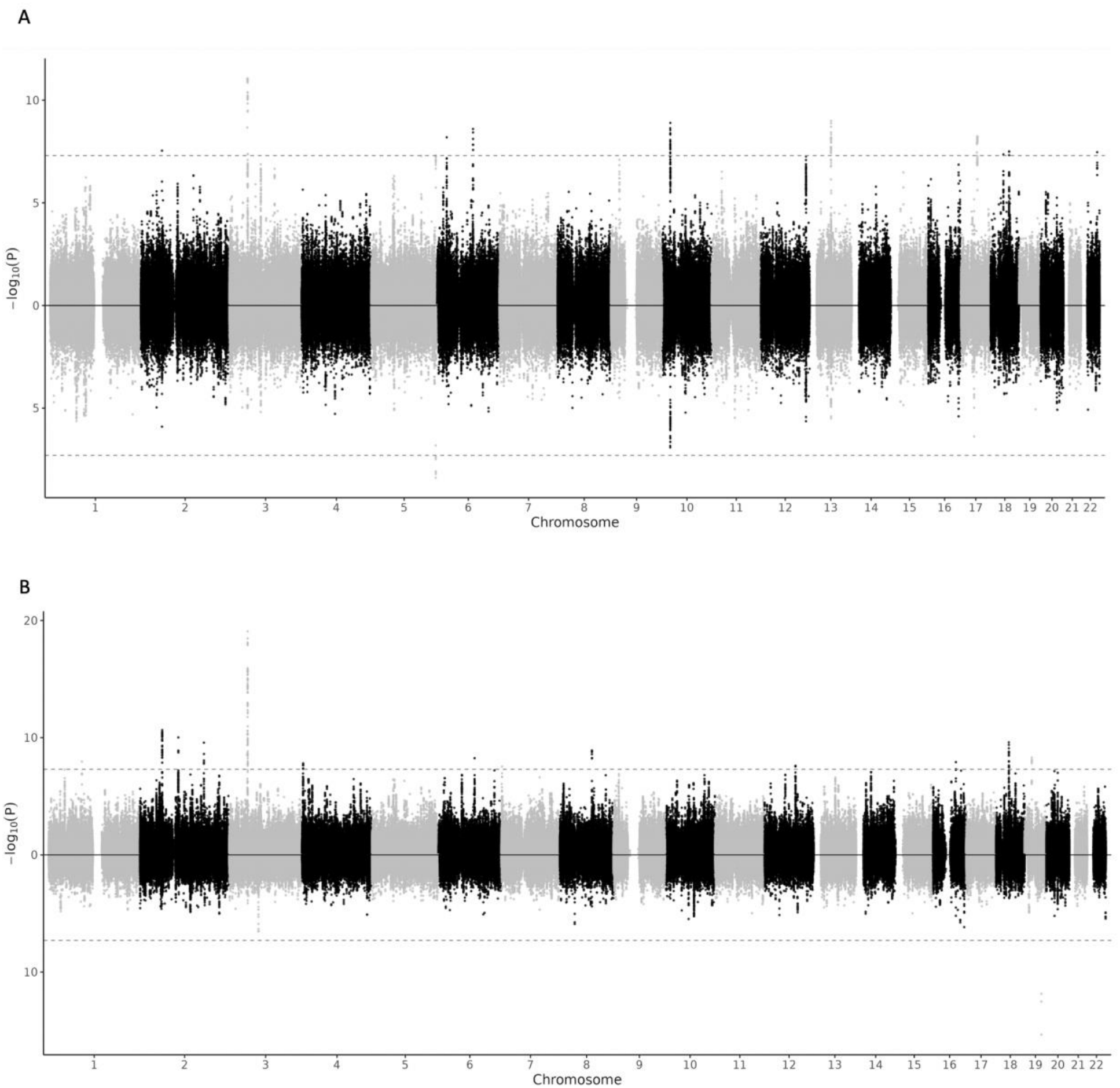
Miami plot comparing GWAS results for (A) years of education (top) and years of education independent of birth year (bottom), (B) age of first birth (top) and age of first birth independent of birth year.

**Supplementary Figure 4.**
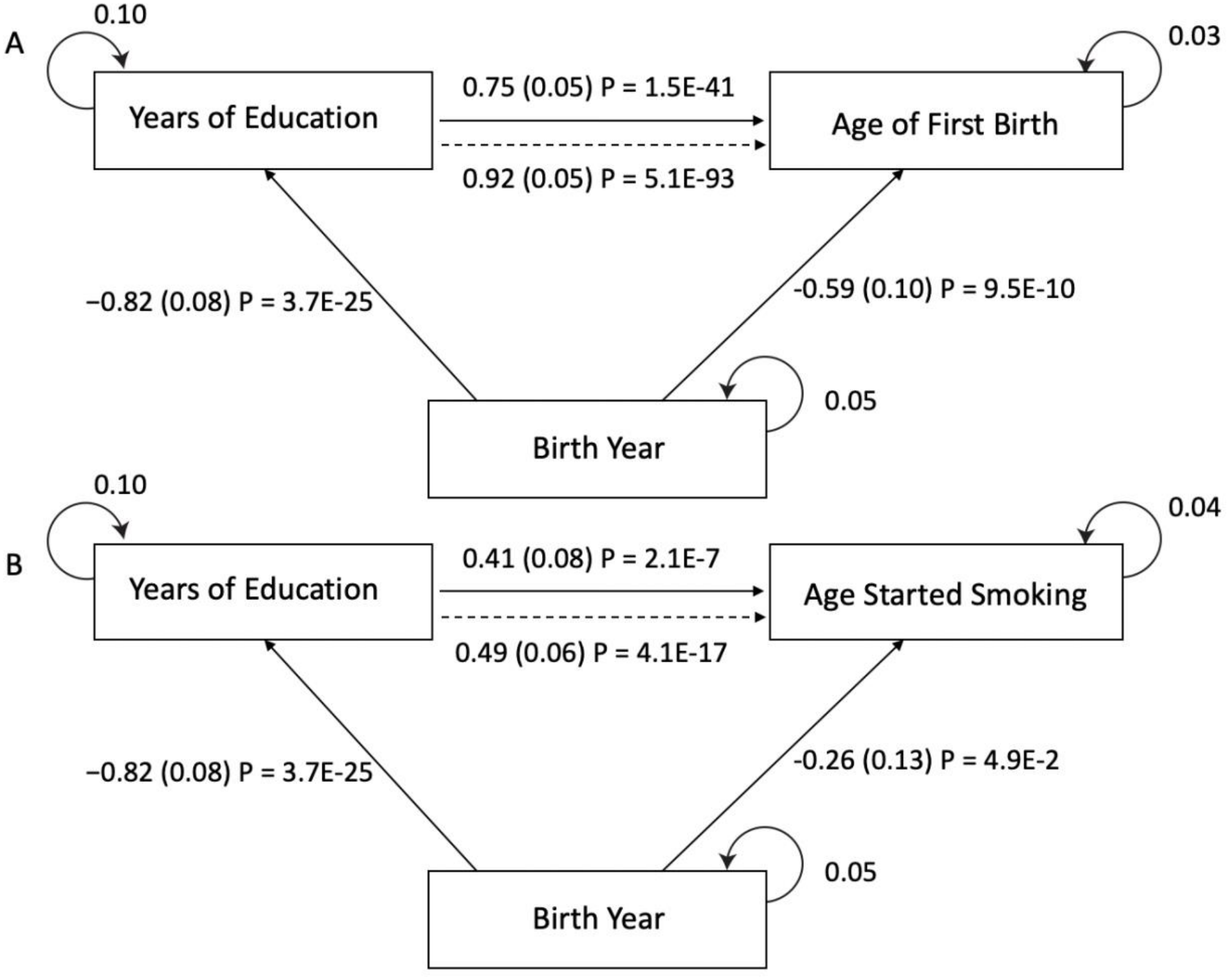
Path diagram illustrating the genetic multiple regression of (A) age of first birth and (B) age started smoking on number of children, conditional on birth year. The dashed path represents the unconditional association.

**Supplementary Figure 5.**
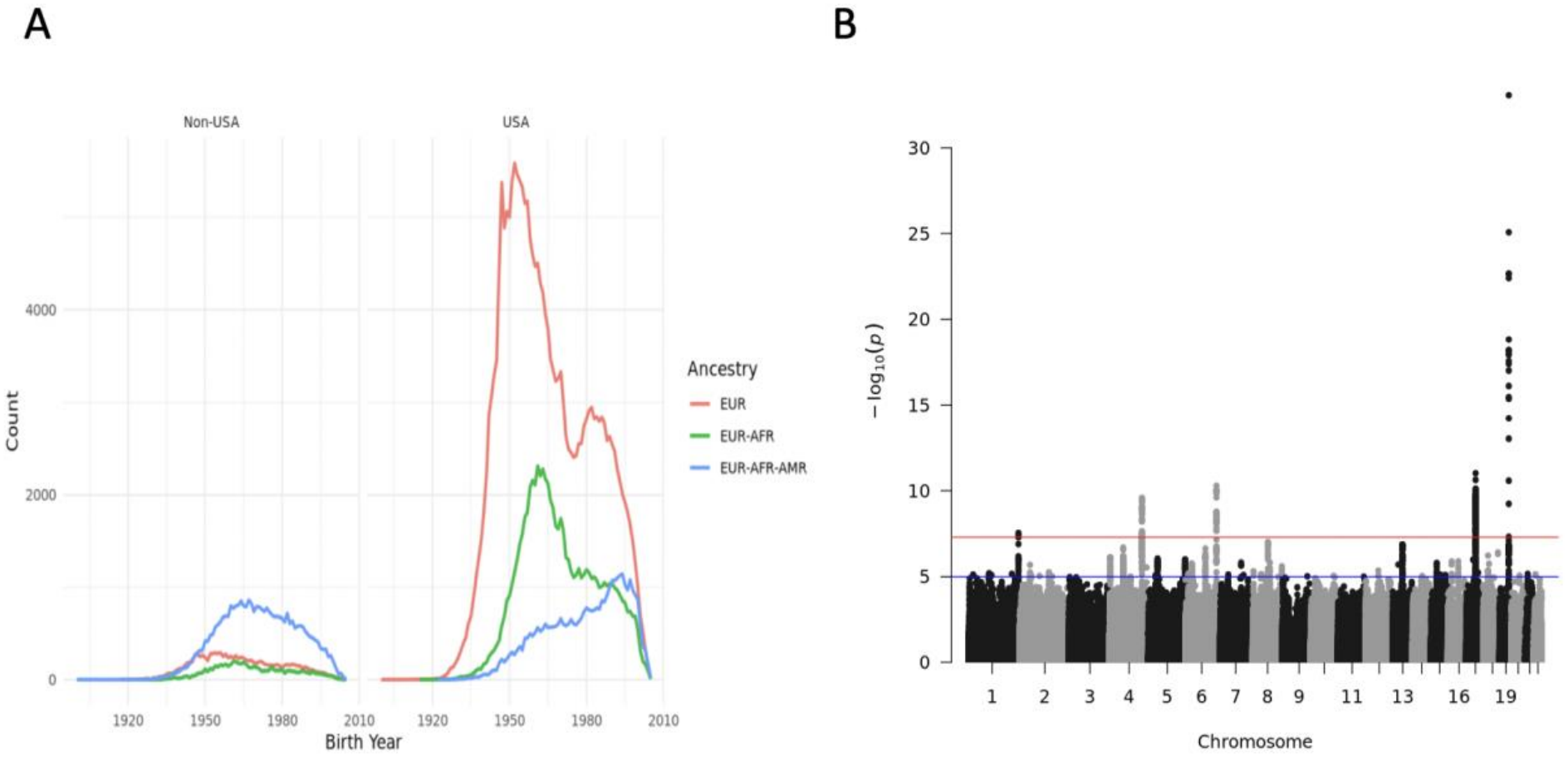
Evaluation of potential bias due to immigration. A: Number of participants by birth year, stratified by whether participants were born in the United States or outside the United States, and further classified by genetic ancestry group in the All of Us cohort. B: Manhattan plot showing the genome-wide association of genetic variants with birth year among participants of European genetic ancestry who were born in the United States.

**Supplementary Figure 6.**
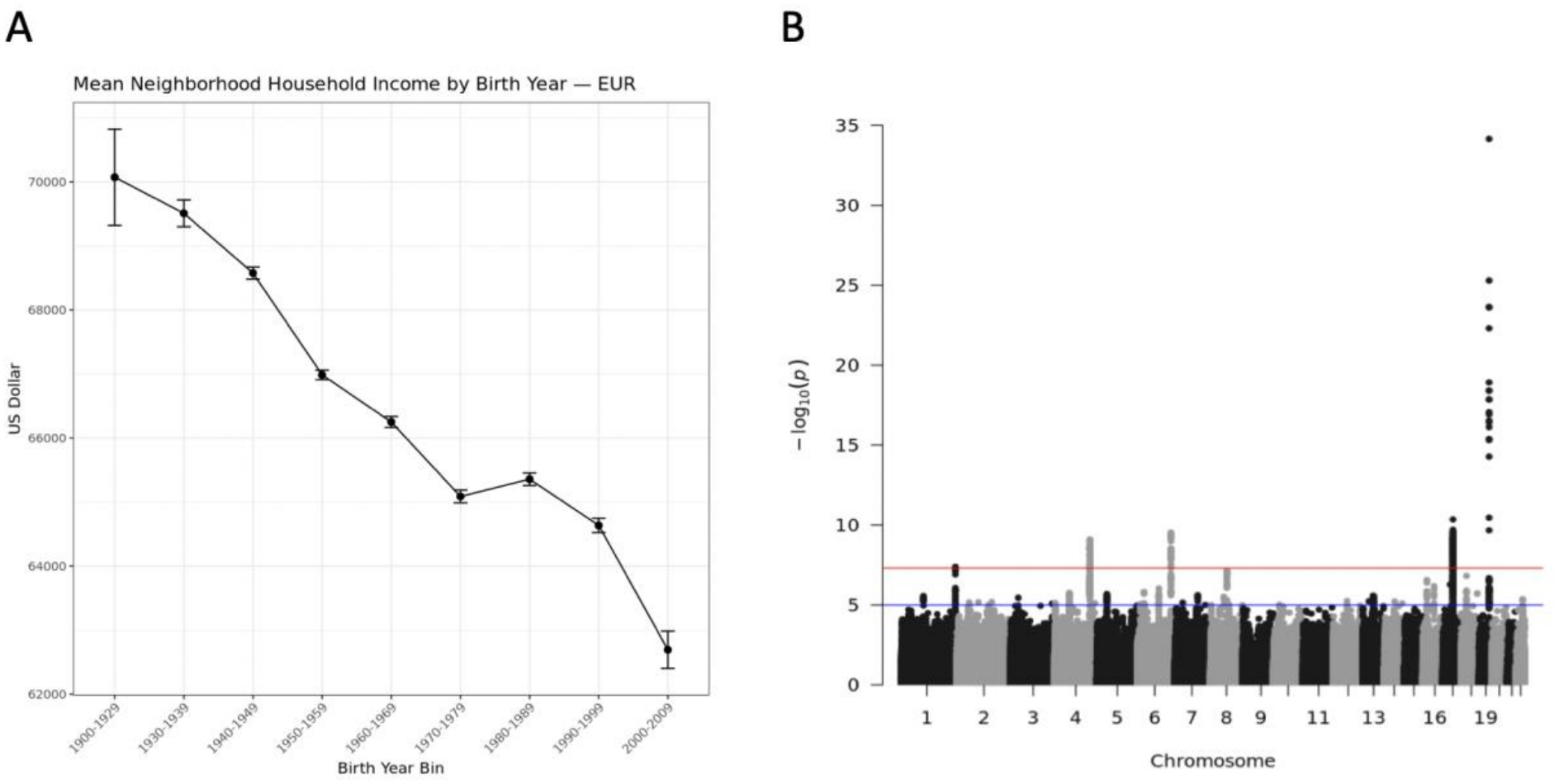
Evaluation of potential bias due to socioeconomic status. A: Median household income in the neighborhood defined by the first three digits of the ZIP code, reported in 2015 inflation-adjusted dollars. Points represent the mean for each birth cohort, and error bars indicate ±1 standard deviation. B: Manhattan plot showing the genome-wide association of genetic variants with birth year among participants of European genetic ancestry adjusted for median household income in the neighborhood.

This note explores the relationship between performing GWAS on birth year and performing logistic regression on the year binned allele frequency to identify variants with change of allele frequency.

Let individual *i* = 1, …, *N* have birth year *Y*_*i*_ and genotype *X*_*i*_. By Hardy-Weinberg equilibrium, we have 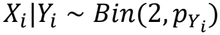 where 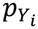 is the allele frequency in year *Y*_*i*_. Birth year GWAS considers linear regression *Y*_*i*_ = *a* + *bX*_*i*_ + *ϵ*_*i*_ with statistics *Z* testing for *b* = 0, whereas year binned allele frequency logistic regression considers 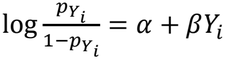 with Wald statistics *W* testing for *β* = 0.

Theorem: Under the assumption that 1) the allele frequency trajectory follows 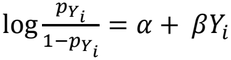, 2) the allele frequency change is small, we have *Z* ≈ *W* asymptotically. Thus, performing GWAS on birth year and performing logistic regression on the year binned allele frequency is approximately asymptotically equivalent.

Proof:

For ordinary least square (OLS), the coefficient is 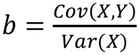. The covariance between genotype and birth year is

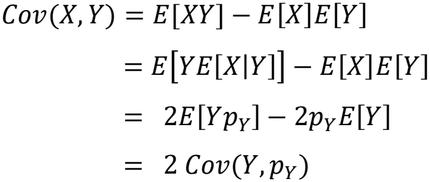

The variance of genotype is

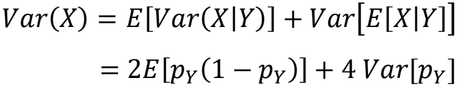

Suppose the allele frequency trajectory follows logistic function:

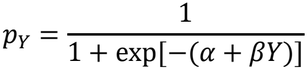

For a relatively small change in allele frequency across birth years, use a first-order Taylor expansion around the mean birth year *μ*_*Y*_:

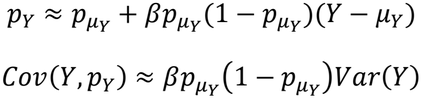

If the allele-frequency variation is small across birth year, we can also approximate

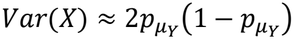

Substituting into the OLS coefficient gives

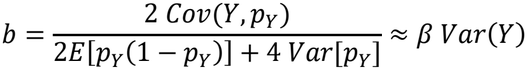

Therefore, the linear slope of birth year on genotype is the logistic slope of per year allele frequency on genotype times the variance of birth year.

The variance of OLS estimator is 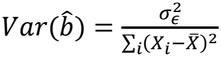. If the allele frequency change is small, 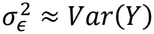 and 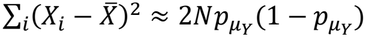. Therefore,

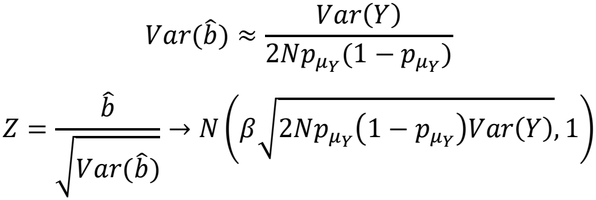

For logistic regression, the log likelihood is 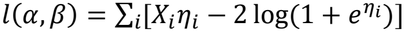 where *η*_*i*_ = *a* + *βY*_*i*_. The score equations are 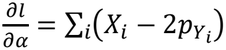 and 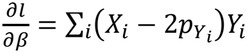.

The Fisher information matrix is 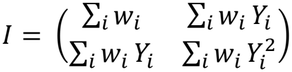 where 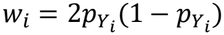. Define 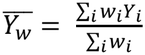, we have

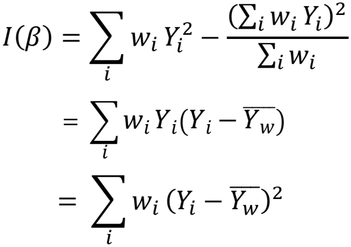

If the allele frequency change is small, we have 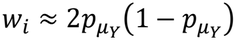 approximately constant, and 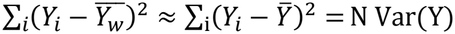. Therefore, the variance of 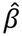 is

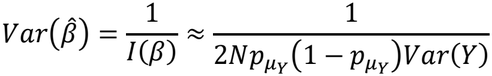

By standard likelihood theory,

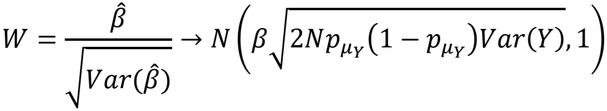

Therefore, we can see that *Z* ≈ *W* asymptotically. The statistical power of birthyear GWAS can then be analytically derived and is determined by allele frequency, sample size, variance in birth year, and the magnitude of change.

